# Unintended birth and maternal anxiety and depressive symptoms in Bangladesh: a nationally representative cross-sectional study

**DOI:** 10.64898/2026.12.27.26371540

**Authors:** Mohammad Khalid Hasan, Ashika Sultana, S. M. Ashraf Ul Hoque, Raihan Kamal Galib, Kamran Ul Baset

## Abstract

**Background and Aims:** Unintended pregnancy has been linked to poorer maternal mental health, but the Bangladeshi evidence rests on one cohort of disadvantaged rural women. Using the 2025 Multiple Indicator Cluster Survey, we estimated the association between the intention status of the last birth and current anxiety and depressive symptoms, and whether socioeconomic position, parity or gendered disadvantage explained it.

**Methods:** We analysed 9,168 women aged 15 to 49 with a live birth in the previous two years. Births were classified as wanted, mistimed or unwanted. Symptoms were measured with the Washington Group Short Set on Functioning-Enhanced, which yields four ordered levels; the pre-specified outcome was level 3 or above, with other thresholds and an ordinal score also analysed. Survey-weighted logistic regression gave odds ratios and marginally standardised risk differences, adjusted for sociodemographic and reproductive characteristics and, in further models, for gender attitudes and sexual autonomy.

**Results:** The last birth was wanted for 78.3% of women, mistimed for 13.7% and unwanted for 8.0%. At the pre-specified level 3 threshold, estimates were not statistically significant (mistimed 1.29, 95% confidence interval 0.96 to 1.73; unwanted 1.27, 0.89 to 1.79). At the lowest threshold the adjusted odds ratio was 1.34 (1.14 to 1.57) for a mistimed and 1.30 (1.05 to 1.61) for an unwanted birth, absolute increases of 6.1 and 5.4 percentage points, with a graded association (1.19 per category, 1.08 to 1.31). Estimates at the most severe level were imprecise (unwanted 1.02, 0.56 to 1.83). Adjustment for gender attitudes and sexual autonomy left the association essentially unchanged (unwanted 1.26, 1.00 to 1.57).

**Conclusion:** An unintended birth was independently associated with a modest upward shift in maternal anxiety and depressive symptoms, without clear evidence of an excess of severe symptoms. This supports brief mental health enquiry in routine antenatal and postnatal care.

**Key Points:** ***What is already known:*** unintended pregnancy is associated with perinatal depression, but the Bangladeshi evidence comes from one disadvantaged rural cohort.

***What is new:*** in a national sample, mistimed and unwanted births were both associated with a small upward shift in symptoms; estimates at the pre-specified moderate threshold were of similar size but not statistically significant, there was no clear excess of severe symptoms, and the association was not explained by poverty, parity or gendered disadvantage.

***Implications:*** brief mental health enquiry belongs in routine antenatal and postnatal care rather than in specialist referral.

## 1 INTRODUCTION

Unintended pregnancy remains among the most common adverse reproductive health events worldwide. Global modelling for 2015 to 2019 estimated 64 unintended pregnancies per 1,000 women aged 15 to 49 years annually, with the burden concentrated in low-income and middle-income countries [1]. Bangladesh has achieved rapid fertility decline, reaching a total fertility rate of 2.3 children per woman and reducing unmet need for family planning among currently married women to 10% by 2022 [2]. A substantial minority of births are nevertheless still reported as mistimed or unwanted, and these births are thought to carry consequences for maternal health that extend well beyond the pregnancy itself.

The best established of these consequences is poorer maternal mental health. A meta-analysis of perinatal depression found depression to be roughly twice as common among women with an unintended pregnancy, with a pooled prevalence of 21% in that group [3]. The Bangladeshi evidence rests largely on one study: a secondary analysis of the JiVitA-1 trial in 19 rural unions of two northern districts, which reported that an unwanted pregnancy raised the risk of depressive symptoms at six months postpartum (adjusted risk ratio 1.32, 95% CI 1.21 to 1.44) whereas a mistimed pregnancy did not (1.05, 0.98 to 1.13) [4]. That study was conducted among socioeconomically disadvantaged rural women, used ad hoc depression items, and was not designed to be nationally representative. The largest national study of anxiety and depression among Bangladeshi women of reproductive age, drawn from the 2022 Demographic and Health Survey, reported moderate to severe anxiety in 4% and moderate to severe depression in 5%, but did not examine pregnancy intention [5]. Pooled national estimates of perinatal depression in Bangladesh are considerably higher, at 19.5% antenatally and 27.8% postnatally, with wide heterogeneity between studies [6]. National research on pregnancy intention in Bangladesh has instead concentrated on the use of maternal health services [7–11].

Any association between pregnancy intention and maternal mental health is open to the objection that both may arise from the woman’s position within her household. Women with little say over contraception, over sexual relations or over their own health care are more likely to experience an unintended pregnancy, and the same circumstances are associated with poorer mental health independently of fertility. A recent national analysis in Bangladesh found that women who justified wife beating and those subject to marital control had higher odds of anxiety and depression [12]. Distinguishing an association that reflects pregnancy intention from one that reflects gendered disadvantage therefore requires these circumstances to be measured and accounted for, which few previous studies have been able to do.

The Bangladesh Multiple Indicator Cluster Survey 2025 measured the intention status of the last birth, standardised anxiety and depression items, and indicators of gender attitudes and sexual autonomy in the same woman at national scale. The 2022 Demographic and Health Survey also collected anxiety and depression scales alongside birth intentions [5,12], but to our knowledge no national analysis in Bangladesh has examined pregnancy intention in relation to these symptoms. The 2025 survey therefore allows the question to be examined outside a single rural cohort and with the principal alternative explanation directly addressed.

We estimated the association between the intention status of the last birth and current symptoms of anxiety and depression among women who gave birth in the two years before interview, quantified how much of that association was attributable to socioeconomic position and parity, and tested whether it persisted after accounting for gender attitudes and women’s autonomy within the household.

## 2 METHODS

### 2.1 Study Design and Data Source

We conducted a cross-sectional secondary analysis of the Bangladesh Multiple Indicator Cluster Survey (MICS) 2025, a nationally representative household survey carried out by the Bangladesh Bureau of Statistics with technical support from UNICEF [13]. The survey employed a stratified two-stage cluster design, with enumeration areas selected within 131 sampling strata defined by geographic area and urban or rural residence, and households selected systematically within each enumeration area. We used the women’s file, linked to the household file for the religion and ethnicity of the household head. Reporting follows the STROBE statement for cross-sectional studies [14].

### 2.2 Participants

Women were eligible if they were aged 15 to 49 years, had completed an individual interview, had a live birth in the two years before interview, and answered the pregnancy intention questions. Of 64,405 women with a completed interview, 9,542 had a live birth in the two years before interview, 9,539 reported the intention status of that birth, and 9,535 had complete covariate data. A further 367 women did not complete the anxiety and depression items, leaving 9,168 women in the analytic sample (Fig 1). Because births are dated by month, a small proportion of births reported within the two-year window (4.1% of the 9,535 eligible women) were 24 months old at interview; these were retained.

**FIGURE 1.**
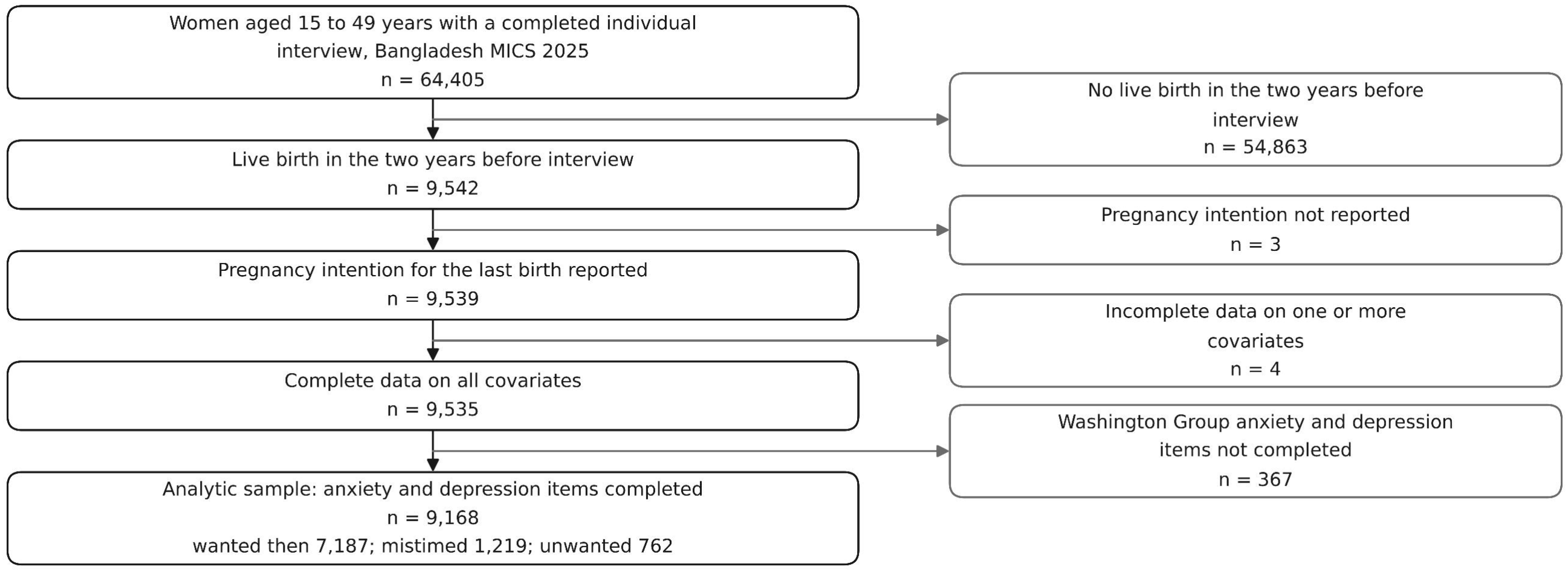
Derivation of the analytic sample. Bangladesh Multiple Indicator Cluster Survey 2025.

### 2.3 Exposure

The exposure was the intention status of the last live birth at the time of conception, derived from two questions asked of all women with a recent birth: whether they had wanted to become pregnant at that time and, if not, whether they had wanted to wait until later or had wanted no more children. Women were classified as wanted then (the reference category), mistimed, or unwanted. We examined each category against the reference, tested for linear trend across the three ordered categories, and additionally report a binary contrast of any unintended birth against wanted then, for comparability with the earlier literature, which has generally used the binary form.

### 2.4 Outcome

Anxiety and depressive symptoms were measured with the Washington Group Short Set on Functioning-Enhanced. This instrument asks separately how often a respondent feels worried, nervous or anxious, and how often she feels depressed, then asks about the intensity of those feelings on the last occasion. Frequency and intensity are combined into four ordered levels, derived exactly as specified in the Washington Group analytic guidelines [15]: level 1, no symptoms reported; level 2, symptoms occurring less often than daily or at low intensity; level 3, daily symptoms of moderate intensity; and level 4, daily symptoms of high intensity, which the Washington Group designates as the disability cut-off. Each woman was assigned the higher of her anxiety and depression levels. Because the classification is ordinal, we estimated associations at each of its three cumulative thresholds, level 2 or above, level 3 or above, and level 4, and additionally treated the four levels as a score. Anxiety and depression were also examined as separate domains. These items capture current symptoms at the time of interview rather than symptoms during pregnancy or the immediate postpartum period, and they constitute a population screening measure rather than a clinical diagnosis.

### 2.5 Covariates

Covariates were selected a priori as plausible common causes of pregnancy intention and of symptoms, rather than on the basis of statistical significance: maternal age group (15 to 19, 20 to 24, 25 to 34, 35 to 49 years), education (none, primary, secondary, higher), household wealth quintile, urban or rural residence, division, religion and ethnicity of the household head, parity (one, two, or three or more children ever born), marital status, months since the birth (under 12, 12 to 23, 24 or more), and the presence of a functional difficulty in a non-affective domain, because the Washington Group affect items are strongly associated with difficulties in other domains. Antenatal and postnatal care use and current contraceptive use were not adjusted for, as both may lie on the causal pathway.

Three further variables captured gender attitudes and women’s autonomy within the household. The survey asked whether a husband is justified in beating his wife in each of five situations, and we classified a woman as endorsing wife beating if she answered yes to at least one. It also asked whether she could refuse sex with her husband, and who decides about her health care. The survey contains no measure of experienced violence, and none relating to violence or mistreatment during pregnancy or childbirth, so these variables index gendered norms and autonomy rather than victimisation. Because each is measured at interview and could in principle be affected by the birth, they were added in separate models rather than included in the main adjustment set.

### 2.6 Statistical Analysis

Data were analysed in Python 3.11 using design-based estimators. All estimates incorporated the women’s sample weights, clusters as primary sampling units and the design strata, and were obtained by Taylor linearisation with subpopulation estimation on the full women’s file, so that the variance calculation retained all sampled clusters. Confidence intervals used the t distribution with degrees of freedom equal to the number of clusters minus the number of strata (3,018). Weighted prevalences are presented with 95% confidence intervals.

Associations were estimated by survey-weighted logistic regression. A first model adjusted for age group, residence, division and other functional difficulty; the full model additionally included education, wealth quintile, religion, ethnicity, parity, marital status and recall interval. We present odds ratios with 95% confidence intervals and exact P values, together with adjusted risk differences in percentage points obtained by marginal standardisation over the observed covariate distribution [16], with delta-method confidence intervals. To identify which circumstances accounted for the association observed before adjustment, the full model was also constructed in blocks, adding education, then wealth, then parity, then the remaining covariates. Robustness to gendered disadvantage was assessed by adding each of the three gender variables to the full model, singly and together.

We tested effect modification by parity, household poverty, residence, and each of the three gender variables using product terms, and present stratum-specific estimates only alongside the interaction P value. For every outcome we calculated the minimum detectable difference as 2.8 times the standard error of the adjusted risk difference, corresponding to 80% power at a two-sided alpha of 0.05, so that results without statistical significance could be interpreted against the precision available. Sensitivity analyses restricted the sample to births in the past 12 months, excluded women who were currently pregnant, estimated prevalence ratios by modified Poisson regression [17], and calculated E-values for unmeasured confounding [18] using the square root of the odds ratio as the approximate risk ratio, as recommended for a common outcome. Missing data were handled by complete-case analysis; missingness was 3.8% for the anxiety and depression items and below 0.3% for all other variables.

Associations between pregnancy intention and four indicators of maternal and newborn care for the same birth were also estimated in this sample. Because those outcomes have been examined in four previous Bangladeshi surveys and are not the subject of this paper, they are reported in full in S4 Table, with the four outcomes corrected together for multiplicity by the Holm method [19], and are discussed only briefly.

This study was not prospectively registered. The analysis followed a written plan prepared before any association between the exposure and any outcome was examined; at that point only marginal distributions had been inspected. That plan specified a single dichotomy of the classification at level 3. The decision to report all three thresholds together with the ordinal score was taken during the analysis, because only 71 women in the unwanted group reached the level 3 threshold and the resulting estimate was imprecise. All thresholds are reported. No variable selection procedure was used: the covariate set was fixed in advance on substantive grounds, and no covariate was added or removed on the basis of a P value, a change in the effect estimate or model fit. The block-by-block sequence in Table 4 shows how the estimate behaves under a fixed, pre-specified ordering and is descriptive rather than inferential.

## 3 RESULTS

### 3.1 Participants and Pregnancy Intention

Of 64,405 women aged 15 to 49 years who completed an individual interview, 9,542 had a live birth in the two years preceding the survey, 9,539 answered both pregnancy intention questions, and 9,535 had complete covariate data. A further 367 women did not complete the functioning module, leaving 9,168 women in the analytic sample. Fig 1 shows the derivation. All estimates account for the two-stage sample design, comprising 3,149 primary sampling units and 3,018 degrees of freedom.

The last birth was wanted at that time for 78.3% of women (95% CI 77.3 to 79.3), mistimed for 13.7% (12.9 to 14.5) and unwanted for 8.0% (7.4 to 8.6), representing 7,187, 1,219 and 762 women in the analytic sample.

Table 1 presents the characteristics of the 9,535 eligible women, including the 367 without outcome data, by the intention status of the last birth. Pregnancy intention was strongly patterned by age, education, wealth and, most markedly, by parity. Among women whose last birth was unwanted, 39.7% were aged 35 to 49 years compared with 8.3% of women whose birth was wanted, 12.7% had no formal education compared with 3.7%, and 89.0% had already borne three or more children compared with 22.7%. Expressed the other way round, an unwanted last birth was reported by 23.4% of women with no education and 2.8% of women with higher education, and by 0.4%, 2.2% and 25.6% of women of parity one, two, and three or more. The three measures of gender attitudes and autonomy were also unevenly distributed: 33.6% of women whose last birth was unwanted endorsed wife beating in at least one situation compared with 26.3% of women whose birth was wanted, and 25.5% compared with 17.9% reported that they could not refuse sex with their husband.

**TABLE 1.** Characteristics of women with a live birth in the two years preceding the survey, by the intention status of that birth, Bangladesh Multiple Indicator Cluster Survey 2025 (n = 9,535, including 367 women who did not complete the anxiety and depression items).

| **Characteristic** | **Wanted then (n = 7459)** | **Mistimed (n = 1309)** | **Unwanted (n = 767)** | **All (n = 9535)** |
|---|---|---|---|---|
| **Mother's age at interview, years** |  |  |  |  |
| 15-19 | 14.5 | 21.2 | 2.1 | 14.4 |
| 20-24 | 34.0 | 42.5 | 5.4 | 32.9 |
| 25-34 | 43.2 | 31.9 | 52.8 | 42.4 |
| 35-49 | 8.3 | 4.3 | 39.7 | 10.3 |
| **Education** |  |  |  |  |
| None | 3.7 | 3.1 | 12.7 | 4.3 |
| Primary | 15.0 | 16.6 | 31.8 | 16.6 |
| Secondary | 54.7 | 55.5 | 46.9 | 54.2 |
| Higher | 26.6 | 24.8 | 8.6 | 24.9 |
| **Wealth quintile** |  |  |  |  |
| Poorest | 17.1 | 20.6 | 28.3 | 18.5 |
| Second | 18.4 | 21.7 | 22.0 | 19.1 |
| Middle | 20.2 | 20.9 | 18.6 | 20.2 |
| Fourth | 22.4 | 21.1 | 18.3 | 21.9 |
| Richest | 21.9 | 15.7 | 12.8 | 20.3 |
| **Parity** |  |  |  |  |
| 1 birth | 42.9 | 31.5 | 1.7 | 38.0 |
| 2 births | 34.4 | 46.9 | 9.2 | 34.1 |
| 3+ births | 22.7 | 21.6 | 89.0 | 27.9 |
| **Marital status** |  |  |  |  |
| Currently married | 99.4 | 99.4 | 99.1 | 99.4 |
| Formerly married | 0.6 | 0.6 | 0.9 | 0.6 |
| **Time since the birth** |  |  |  |  |
| <12 months | 45.4 | 47.4 | 48.4 | 45.9 |
| 12-23 months | 50.2 | 49.3 | 48.5 | 49.9 |
| 24+ months | 4.4 | 3.3 | 3.1 | 4.1 |
| **Residence** |  |  |  |  |
| Urban | 28.3 | 29.8 | 26.6 | 28.4 |
| Rural | 71.7 | 70.2 | 73.4 | 71.6 |
| **Division** |  |  |  |  |
| Barishal | 4.7 | 4.9 | 7.8 | 5.0 |
| Chattogram | 25.3 | 18.9 | 17.1 | 23.8 |
| Dhaka | 24.5 | 27.1 | 28.9 | 25.2 |
| Khulna | 9.9 | 11.3 | 8.3 | 9.9 |
| Mymensingh | 7.4 | 8.6 | 11.4 | 7.9 |
| Rajshahi | 10.5 | 14.9 | 11.8 | 11.2 |
| Rangpur | 10.3 | 10.8 | 10.6 | 10.4 |
| Sylhet | 7.4 | 3.5 | 4.1 | 6.6 |
| **Other characteristics** |  |  |  |  |
| Religion: Islam | 93.2 | 94.8 | 95.5 | 93.6 |
| Ethnic minority household | 0.5 | 0.2 | 0.3 | 0.5 |
| Any other functional difficulty | 1.2 | 1.3 | 2.4 | 1.3 |
| Justifies wife beating in at least one situation | 26.3 | 28.0 | 33.6 | 27.1 |
| Cannot refuse sex with her husband | 17.9 | 19.7 | 25.5 | 18.8 |
| Husband alone decides her health care | 22.8 | 28.9 | 26.9 | 23.9 |

Note: values are weighted column percentages; group sizes are unweighted. Percentages are weighted for the complex sample design and may not sum to 100 because of rounding. The final three rows are defined in Section 2.5; the survey contains no measure of experienced violence. The analytic sample for the regression models is 9,168 women.

### 3.2 Distribution of Symptoms

Table 2 gives the distribution of the four-level classification by pregnancy intention. The levels are mutually exclusive and sum to 100% within each column. Symptoms were graded consistently by intention status: 62.6% of women whose last birth was unwanted were at level 1, with no symptoms reported, compared with 71.6% of women whose birth was wanted, while 28.5% compared with 23.6% were at level 2, 5.8% compared with 2.8% at level 3, and 3.2% compared with 2.1% at level 4. Women whose birth was mistimed occupied an intermediate position at every level. Overall, 29.8% of women were at level 2 or above, 5.3% at level 3 or above and 2.2% at level 4.

**TABLE 2.** Distribution of the four-level anxiety and depression classification, overall and by pregnancy intention.

| **Classification level** | **All** | **Wanted then** | **Mistimed** | **Unwanted** |
|---|---|---|---|---|
| Level 1, no symptoms reported | 70.2 (69.0 to 71.4) | 71.6 (70.2 to 72.9) | 66.8 (63.7 to 70.0) | 62.6 (58.5 to 66.6) |
| Level 2, symptoms less than daily or of low intensity | 24.5 (23.3 to 25.6) | 23.6 (22.3 to 24.8) | 27.3 (24.3 to 30.4) | 28.5 (24.7 to 32.2) |
| Level 3, daily symptoms of moderate intensity | 3.1 (2.7 to 3.5) | 2.8 (2.4 to 3.2) | 3.4 (2.3 to 4.5) | 5.8 (3.9 to 7.6) |
| Level 4, daily symptoms of high intensity | 2.2 (1.9 to 2.6) | 2.1 (1.7 to 2.5) | 2.4 (1.5 to 3.4) | 3.2 (1.8 to 4.6) |

Note: values are weighted percentages (95% confidence intervals). The four levels are mutually exclusive and sum to 100% within each column. Level 4 is the threshold the Washington Group designates as the disability cut-off.

### 3.3 Pregnancy Intention and Symptoms of Anxiety and Depression

Both forms of unintended birth were associated with raised symptoms. At the lowest threshold of the classification, level 2 or above, the fully adjusted odds ratio was 1.34 (95% CI 1.14 to 1.57; P < .001) for a mistimed birth and 1.30 (1.05 to 1.61; P = .02) for an unwanted birth, corresponding to adjusted risk differences of 6.1 percentage points (2.6 to 9.5) and 5.4 percentage points (0.8 to 10.1) against a baseline prevalence of 28.4%. There was a graded association across the three ordered intention categories, with an odds ratio of 1.19 per category (1.08 to 1.31; P < .001). Treating the four levels as an ordinal score gave the same picture, with a mean increase of 0.078 levels (0.032 to 0.124; P < .001) for a mistimed birth and 0.073 levels (0.004 to 0.142; P = .04) for an unwanted birth.

The association became progressively weaker as the threshold was raised. For symptoms at level 3 or above the adjusted odds ratio for an unwanted birth was 1.27 (0.89 to 1.79; P = .19), and at level 4 alone it was 1.02 (0.56 to 1.83; P = .96); the corresponding estimates for a mistimed birth were 1.29 (0.96 to 1.73; P = .09) and 1.33 (0.85 to 2.10; P = .21). The point estimates at the two lower thresholds are of similar magnitude, and the loss of statistical significance at the higher thresholds is accompanied by a marked loss of precision: only 71 and 26 women in the unwanted group reached level 3 and level 4 respectively, and the minimum detectable differences were 2.7 and 1.7 percentage points. An effect of comparable size at the thresholds the data can support, diminishing only where events become rare, is the pattern expected from a shift across the whole symptom distribution rather than from a concentration of severe illness in one group.

Table 3 reports the associations at each threshold and Fig 2 displays the fully adjusted estimates. When anxiety and depression were examined as separate domains, the estimate for an unwanted birth was larger for anxiety (1.47, 0.98 to 2.21) than for depression (0.94, 0.59 to 1.51), while the reverse held for a mistimed birth (1.15, 0.82 to 1.62 and 1.37, 0.98 to 1.93); none of these four estimates reached conventional statistical significance and the confidence intervals overlap substantially (S3 Table).

**FIGURE 2.**
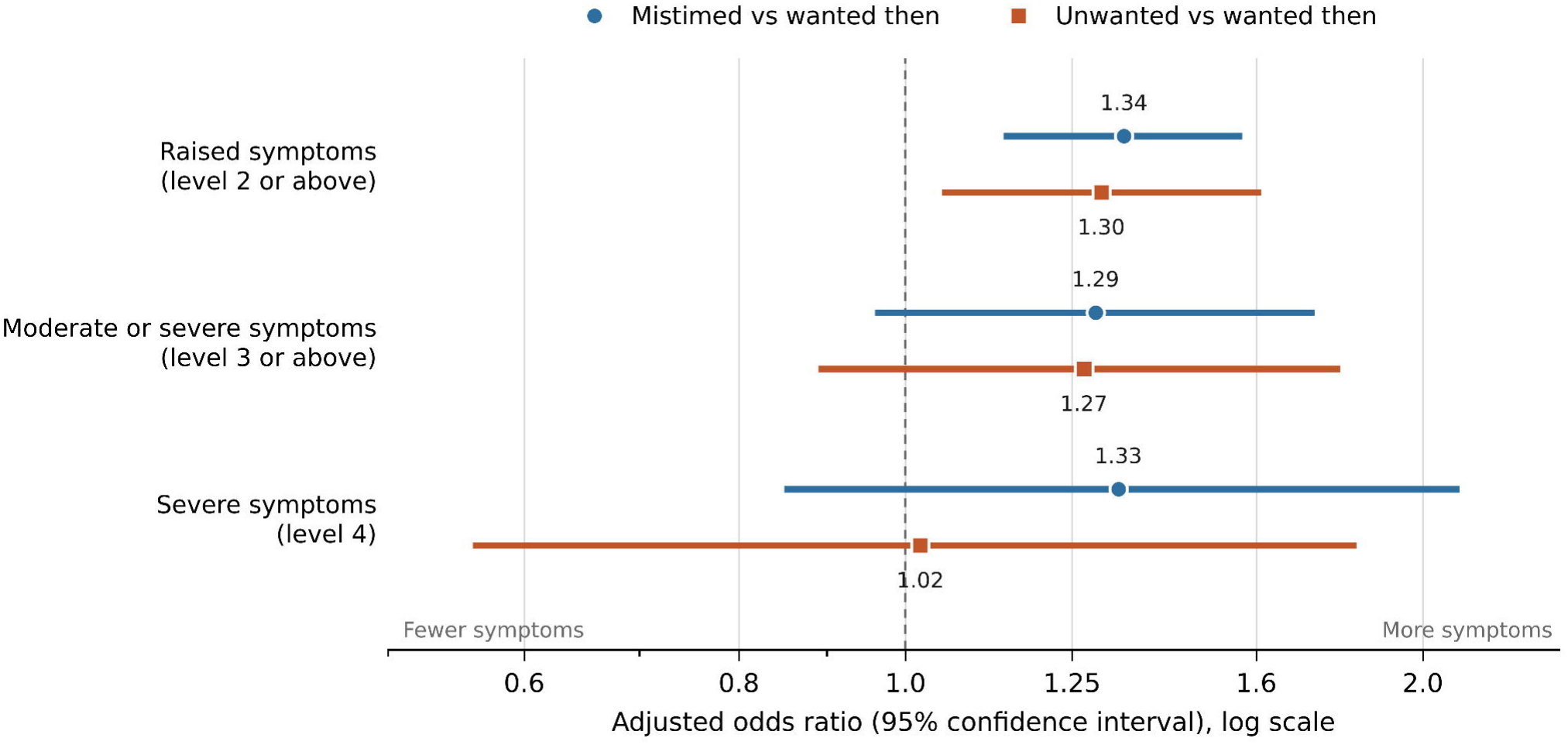
Adjusted associations between the intention status of the last birth and symptoms of anxiety and depression at each threshold of the four-level classification. Odds ratios are from the full model, relative to a birth that was wanted at that time, and are adjusted for maternal age group, education, wealth quintile, urban or rural residence, division, religion, ethnic minority household status, parity, marital status, time since the birth and any other functional difficulty. The thresholds are cumulative.

**TABLE 3.** Association between the intention status of the last birth and symptoms of anxiety and depression at each threshold of the classification.

| **Outcome** | **Intention** | **Unadjusted OR (95% CI)** | **Model 1 OR (95% CI)** | **Full model OR (95% CI)** | **P** | **Adjusted risk difference, percentage points (95% CI)** |
|---|---|---|---|---|---|---|
| Raised symptoms (level 2 or above) | Mistimed | 1.25 (1.07 to 1.45) | 1.31 (1.12 to 1.52) | 1.34 (1.14 to 1.57) | <.001 | +6.1 (+2.6 to +9.5) |
|  | Unwanted | 1.50 (1.25 to 1.81) | 1.35 (1.11 to 1.64) | 1.30 (1.05 to 1.61) | .02 | +5.4 (+0.8 to +10.1) |
| Moderate or severe symptoms (level 3 or above) | Mistimed | 1.21 (0.91 to 1.60) | 1.33 (1.00 to 1.77) | 1.29 (0.96 to 1.73) | .09 | +1.3 (-0.3 to +2.9) |
|  | Unwanted | 1.92 (1.41 to 2.62) | 1.49 (1.07 to 2.06) | 1.27 (0.89 to 1.79) | .19 | +1.2 (-0.7 to +3.1) |
| Severe symptoms (level 4) | Mistimed | 1.18 (0.76 to 1.82) | 1.38 (0.89 to 2.15) | 1.33 (0.85 to 2.10) | .21 | +0.7 (-0.5 to +1.8) |
|  | Unwanted | 1.54 (0.94 to 2.53) | 1.30 (0.77 to 2.20) | 1.02 (0.56 to 1.83) | .96 | +0.0 (-1.2 to +1.2) |

Abbreviations: CI, confidence interval; OR, odds ratio.
Note: odds ratios are relative to a birth that was wanted at that time. The three outcomes are cumulative thresholds on the same four-level classification and are therefore not independent of one another. Model 1 is adjusted for maternal age group, urban or rural residence, division and any other functional difficulty. The full model is adjusted for maternal age group, education, wealth quintile, urban or rural residence, division, religion, ethnic minority household status, parity, marital status, time since the birth and any other functional difficulty. Risk differences are average marginal effects from the full model.

### 3.4 Contribution of Socioeconomic Position and Parity

Table 4 reports the change in each estimate as covariates were added in blocks, and Fig 3A displays it. For symptoms at level 2 or above, the odds ratio for an unwanted birth moved from 1.50 before adjustment to 1.35 on accounting for age, residence, division and other functional difficulty, and thereafter changed very little as education (1.32), wealth (1.31), parity (1.29) and the remaining covariates (1.30) were added, remaining statistically significant at every step. The estimate for a mistimed birth moved in the opposite direction, from 1.25 to 1.34, indicating slight negative confounding.

**FIGURE 3.**
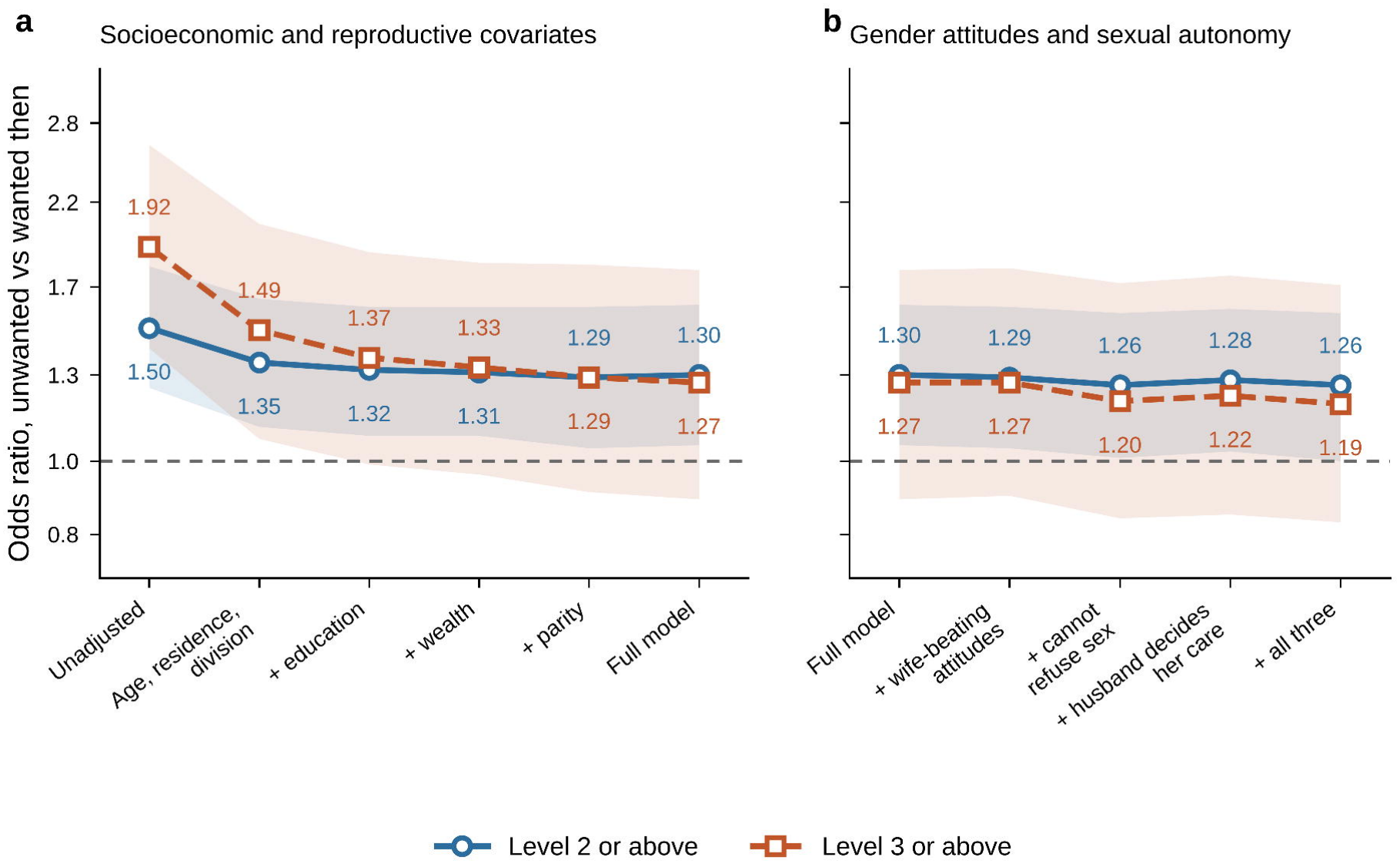
Robustness of the association between an unwanted last birth and symptoms of anxiety and depression. Points are odds ratios for an unwanted compared with a wanted birth and shaded bands are 95% confidence intervals; the solid line (circles) is the outcome at level 2 or above and the dashed line (squares) the outcome at level 3 or above. Panel A adds socioeconomic and reproductive covariates in blocks, each position adding the named block to the one preceding it. Panel B begins from the full model and adds measures of gender attitudes and sexual autonomy.

**TABLE 4.**
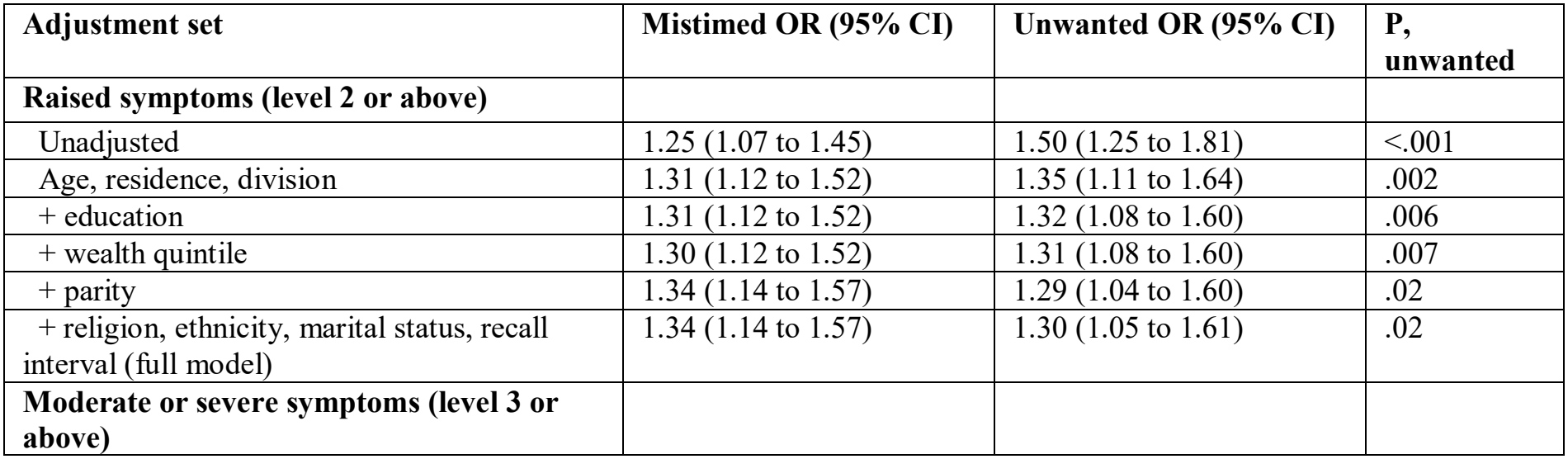
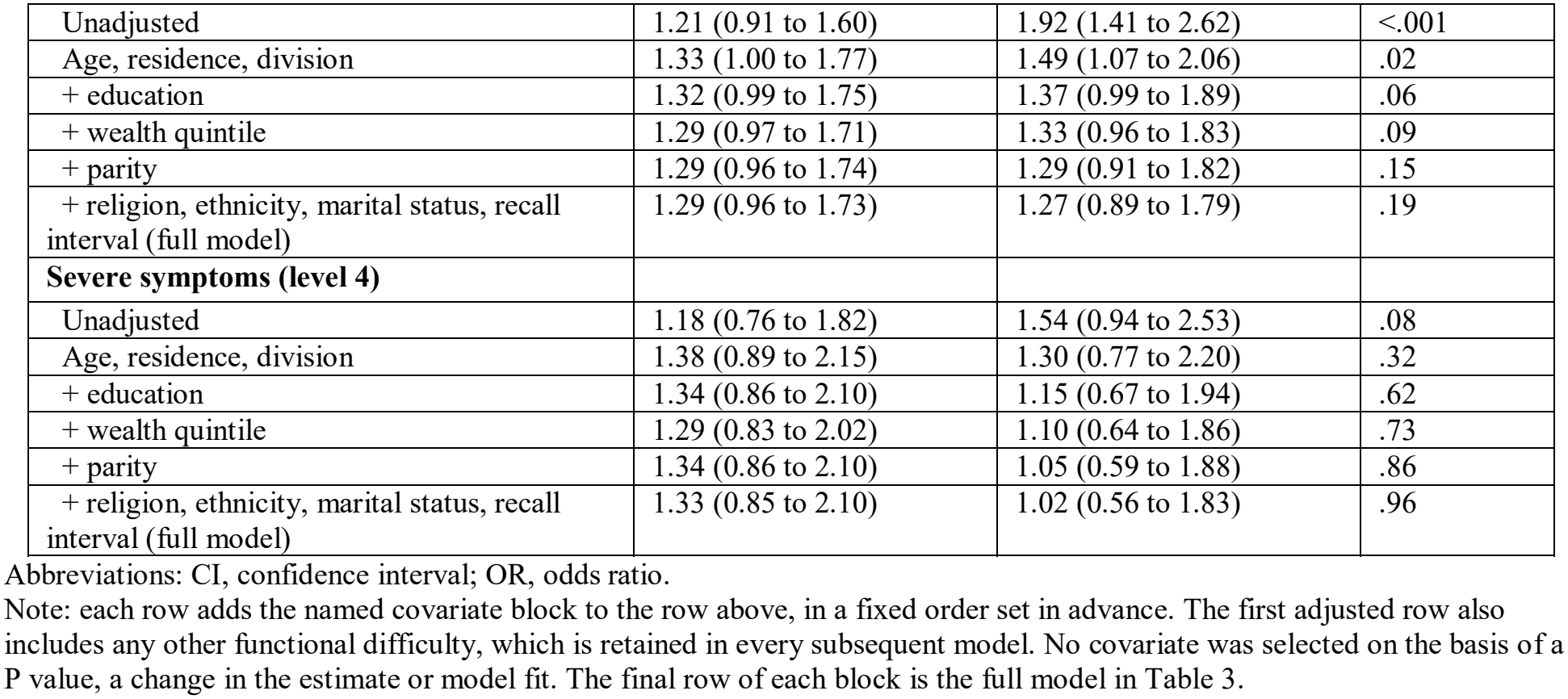
Change in the association between the intention status of the last birth and symptoms of anxiety and depression as covariates are added in blocks.

At the level 3 threshold the pattern differed. The unadjusted odds ratio for an unwanted birth of 1.92 fell to 1.49 on the first adjustment block and then to 1.37 with education, 1.33 with wealth and 1.29 with parity, losing statistical significance after education was added. Socioeconomic position therefore accounted for a substantially greater share of the crude association at the higher threshold than at the lower one, which is consistent with severe symptoms being more strongly socially patterned than mild ones.

### 3.5 Gender Attitudes and Sexual Autonomy

Endorsement of wife beating and inability to refuse sex were each independently associated with raised symptoms after full adjustment, with odds ratios of 1.20 (1.06 to 1.34; P = .003) and 1.19 (1.03 to 1.36; P = .02); husband-only decision making about the woman’s health care was not (1.03, 0.91 to 1.17; P = .62). Since the first two were also more common among women whose birth was unwanted, they are plausible confounders of the main association.

Adding them to the model left that association essentially unchanged. For symptoms at level 2 or above the odds ratio for an unwanted birth was 1.30 (1.05 to 1.61) in the full model, 1.29 (1.04 to 1.60) with wife-beating attitudes added, 1.26 (1.01 to 1.57) with inability to refuse sex added, 1.28 (1.03 to 1.59) with husband-only health decisions added, and 1.26 (1.00 to 1.57; P = .05) with all three added together. The estimate for a mistimed birth was if anything slightly strengthened, reaching 1.36 (1.15 to 1.59) in the fullest model. Table 5 reports these models and Fig 3B displays them.

**TABLE 5.** Association between the intention status of the last birth and symptoms of anxiety and depression after further adjustment for gender attitudes and sexual autonomy.

| **Model** | **Mistimed OR (95% CI)** | **Unwanted OR (95% CI)** | **P, unwanted** | **n** |
|---|---|---|---|---|
| **Raised symptoms (level 2 or above)** |  |  |  |  |
| Full model | 1.34 (1.14 to 1.57) | 1.30 (1.05 to 1.61) | .02 | 9168 |
| Adding attitudes justifying wife beating | 1.33 (1.13 to 1.56) | 1.29 (1.04 to 1.60) | .02 | 9150 |
| Adding inability to refuse sex | 1.36 (1.16 to 1.60) | 1.26 (1.01 to 1.57) | .04 | 8776 |
| Adding husband-only decisions on her health care | 1.34 (1.14 to 1.58) | 1.28 (1.03 to 1.59) | .02 | 9110 |
| Adding all three measures | 1.36 (1.15 to 1.59) | 1.26 (1.00 to 1.57) | .05 | 8760 |
| **Moderate or severe symptoms (level 3 or above)** |  |  |  |  |
| Full model | 1.29 (0.96 to 1.73) | 1.27 (0.89 to 1.79) | .19 | 9168 |
| Adding attitudes justifying wife beating | 1.30 (0.96 to 1.74) | 1.27 (0.90 to 1.80) | .18 | 9150 |
| Adding inability to refuse sex | 1.29 (0.95 to 1.75) | 1.20 (0.84 to 1.72) | .31 | 8776 |
| Adding husband-only decisions on her health care | 1.30 (0.97 to 1.75) | 1.22 (0.85 to 1.76) | .28 | 9110 |
| Adding all three measures | 1.29 (0.95 to 1.76) | 1.19 (0.83 to 1.71) | .33 | 8760 |

Abbreviations: CI, confidence interval; OR, odds ratio.
Note: each row is the full model with the named variable or variables added. Endorsement of wife beating denotes answering yes for at least one of five situations. The survey contains no measure of experienced violence. Sample sizes differ because of item non-response.

### 3.6 Sensitivity Analyses and Effect Modification

The association with symptoms at level 2 or above was robust across every sensitivity analysis. Restricting the sample to births in the past 12 months gave an adjusted odds ratio of 1.42 (1.03 to 1.96; P = .03) for an unwanted birth, and excluding women who were currently pregnant gave 1.31 (1.06 to 1.63; P = .01). The prevalence ratio from modified Poisson regression was 1.18 (1.03 to 1.35; P = .01), and the binary contrast of any unintended against wanted birth gave 1.32 (1.15 to 1.52; P < .001). The E-value for the point estimate was 1.54 and that for the confidence limit nearest the null 1.18, indicating that an unmeasured confounder would need to be associated with both exposure and outcome by a risk ratio of at least 1.54, over and above the measured covariates, to account for the finding. Corresponding estimates at the level 3 threshold were consistent in direction and less precise (S1 Table).

There was no evidence that the association differed according to whether the birth was the woman’s first (interaction P = .76), by household poverty (P = .52), by urban or rural residence (P = .51), or by any of the three gender variables (P = .41, .09 and .37); stratum-specific estimates are therefore not interpreted separately (S2 Table).

Pregnancy intention showed no independent association with any of the four indicators of maternal and newborn care examined in the same sample. For an unwanted birth the fully adjusted odds ratios were 0.87 (0.70 to 1.08) for four or more antenatal care visits, 0.97 (0.77 to 1.21) for facility delivery, 0.95 (0.76 to 1.18) for a postnatal health check and 0.97 (0.79 to 1.20) for early initiation of breastfeeding, and none remained significant after Holm correction. The substantial differences present before adjustment were accounted for by education, wealth and parity. Full results are given in S4 Table.

## 4 DISCUSSION

In this national sample of Bangladeshi women who had given birth within the previous two years, one birth in five was mistimed or unwanted. An unintended birth was independently associated with a modest upward shift across the whole distribution of current anxiety and depressive symptoms, about five to six additional women with raised symptoms per hundred, with no clear excess at the most severe level. It was not explained by socioeconomic position, parity, or the gender attitudes and limits on sexual autonomy that are the most obvious alternative explanation.

The size and direction accord with the literature. A mistimed birth carried 1.34 times the odds of raised symptoms (95% CI 1.14 to 1.57) and an unwanted birth 1.30 times (1.05 to 1.61). Abajobir and colleagues found perinatal depression roughly twice as common after an unintended pregnancy [3], and Surkan and colleagues, in a Bangladeshi cohort, adjusted risk ratios of 1.60 and 1.32 in the third trimester and at six months [4]. Our prevalence ratio of 1.18 (1.03 to 1.35) is smaller than both, plausibly because the Washington Group items capture symptoms up to two years after the birth, allowing any peripartum excess to resolve, because they screen rather than diagnose, and because our sample is national while theirs was disadvantaged women in two rural districts. Surkan and colleagues found an effect for unwanted but not mistimed pregnancies, whereas here the two behaved almost identically; with total fertility now 2.3 and contraception widespread a mistimed birth may disrupt more than it once did, though the intervals overlap and the divergence may not be real.

The pattern across thresholds is the clearest finding of this study. The adjusted odds ratio for an unwanted birth was 1.30 at level 2 or above, 1.27 at level 3 and 1.02 at level 4 alone, while the ordinal score rose consistently. Comparable estimates wherever the data support them, attenuating only where events become rare, indicate a modest shift in the whole distribution rather than a concentration of severe illness. Socioeconomic position behaved differently at the two thresholds: adjustment moved the level 2 estimate from 1.35 to 1.30 but the level 3 estimate from 1.49 to 1.29 with loss of significance, mostly through education, so severe symptoms appear more socially patterned than mild ones. A single dichotomy cannot distinguish these, and the distinction matters for services.

A finding of this kind invites the objection that it reflects a woman’s standing in her household. The data support the premise: endorsement of wife beating and inability to refuse sex were each associated with raised symptoms (adjusted odds ratios 1.20 and 1.19), consistent with Tohan and colleagues [12], and both were commoner after an unwanted birth. Yet adjusting for them, singly and together, moved the association only from 1.30 to 1.26, so gendered disadvantage of the kind this survey measures is a parallel risk factor, not the explanation. This is a stronger test than previous Bangladeshi studies have applied, although it tests attitudes and autonomy rather than experienced violence, which the survey does not record.

The implication for practice follows from the shape of the finding rather than its size. Raised symptoms affected 29.8% of recently delivered women, and unintended birth adds five to six points among the fifth concerned. Neither the excess nor its concentration in the mild to moderate range argues for a specialist response, but for brief enquiry about mood within the antenatal and postnatal contacts most Bangladeshi women now attend [2], pregnancy intention being one marker of risk. Pregnancy intention showed no independent association with four indicators of maternal and newborn care once education, wealth and parity were accounted for (S4 Table), unlike four earlier Bangladeshi studies [7–10] but in agreement with Hajizadeh and Nghiem [11].

### 4.1 Strengths and Limitations

The principal limitation is the cross-sectional design and the direction of reporting. Pregnancy intention was reported up to two years after the birth, and a woman who is currently anxious or depressed may be more inclined to describe a past pregnancy as unwanted. This is reverse reporting rather than reverse causation in the conventional sense, and it would inflate the association. It cannot be eliminated by design and applies equally to every cross-sectional study of this question, including the comparisons drawn above. Restricting the analysis to the most recent 12 months, which shortens the recall interval, did not reduce the estimate. Retrospective reporting of wantedness is also subject to rationalisation, since women are reluctant to describe a living child as unwanted [20]; this would bias the comparison towards the null and is unlikely to generate a spurious association.

Second, the Washington Group items measure current rather than perinatal symptoms and screen rather than diagnose. This study therefore describes mental health in the two years following an unintended birth, not postpartum depression, and the prevalence estimates are not comparable with those obtained from diagnostic instruments such as the PHQ-9 or the Edinburgh scale. The 2022 Demographic and Health Survey administered the PHQ-9 and GAD-7, which are validated screening scales [5], and replication of this analysis in those data would be a useful check on our findings.

Third, although we were able to account for gender attitudes and sexual autonomy, the survey contains no measure of experienced intimate partner violence, nor anything on violence or mistreatment during pregnancy or childbirth. Food insecurity, the husband’s pregnancy intention and any history of mental illness preceding the pregnancy were also unmeasured. The E-value of 1.54 indicates the strength an unmeasured confounder would require, over and above the measured covariates, to account for the association; experienced violence is the most plausible candidate to attain it, and the fact that two correlates of violence did not explain the association reduces but does not remove that concern.

Fourth, the gender and autonomy variables were measured at interview and could in principle have been affected by the birth itself, which is why they were added in separate models rather than included in the main adjustment set.

Fifth, the study was not prospectively registered, and the decision to report all thresholds of the classification was taken during analysis, as described in the Methods. All thresholds are reported and the pattern across them is interpreted as a whole, but the analysis is to that extent data-driven.

The strengths of this study are its large nationally representative sample, the use of a standardised and internationally comparable measure of anxiety and depressive symptoms alongside pregnancy intention in the same woman, in what is to our knowledge the first national analysis of this question in Bangladesh, the ability to test the gendered-disadvantage explanation directly, analysis respecting the complex survey design throughout, and the presentation of absolute as well as relative effects together with the minimum difference each comparison was able to detect.

## 5 CONCLUSION

In Bangladesh in 2025, an unintended last birth was independently associated with a modest upward shift across the whole distribution of anxiety and depressive symptoms in the two years following the birth, amounting to approximately five to six additional women with raised symptoms per hundred, with no clear evidence of an excess at the most severe level, where estimates were imprecise. The association held after adjustment for socioeconomic position, parity, gender attitudes and sexual autonomy, and across every sensitivity analysis. A burden of this size and distribution is best met by building brief enquiry about mood into the antenatal and postnatal contacts that most Bangladeshi women now attend, rather than by specialist referral, and it adds a further argument for continued investment in preventing unintended pregnancy.

## Ethics Statement

This study used publicly available, de-identified survey data, and the authors collected no new data. The implementing agencies (Bangladesh Bureau of Statistics and UNICEF Bangladesh) obtained ethical approval and informed consent for MICS 2025. The survey protocol was approved by the icddr,b Ethical Review Committee (ref. PR-24113). No separate ethical review was needed for this secondary analysis. The survey was conducted in accordance with the principles of the Declaration of Helsinki.

## Consent

Informed consent was obtained by the survey teams from all adult respondents, and consent from a parent or guardian together with assent was obtained from respondents younger than 18 years. The authors had access only to anonymised data and had no contact with participants.

## Transparency Statement

Mohammad Khalid Hasan affirms that this manuscript is an honest, accurate and transparent account of the study being reported; that no important aspects of the study have been omitted; and that any discrepancies from the study as planned have been explained.

## Data Availability Statement

The Bangladesh Multiple Indicator Cluster Survey 2025 microdata are distributed by UNICEF at https://mics.unicef.org after registration and approval of a research request, and the authors are not permitted to redistribute them. The analysis code and derived variable definitions supporting the findings of this study are available from the corresponding author on reasonable request.

## Use of Artificial Intelligence

Claude (anthropic) was used to assist in language editing, clarity enhancement, and formatting of this manuscript. The authors reviewed, verified, and approved all content to ensure accuracy and integrity. No AI tool was used for data analysis, interpretation, or the generation of scientific findings.

## Author Contributions

Conceptualization: MKH. Methodology: AS, MKH, RKG. Formal analysis: MKH, KUB, SMAH. Writing (original draft): MKH, AS, RKG. Writing (review and editing): SMAH, KUB. Guarantor: MKH. All authors have read and approved the content presented in the manuscript.

## Data access statement

Mohammad Khalid Hasan had full access to all of the data in this study and takes complete responsibility for the integrity of the data and the accuracy of the data analysis.

## Acknowledgements

The authors acknowledge the Bangladesh Bureau of Statistics and UNICEF for conducting the 2025 Bangladesh Multiple Indicator Cluster Survey (MICS) and making the survey data available for research. We are grateful to the participating households and caregivers whose responses contributed to the survey.

## Patient consent for publication

Not applicable.

## Patient and public involvement

Patients or the public were not involved in the design, or conduct, or reporting, or dissemination plans of our research.

## Supporting Information

**S1 Table.** Sensitivity analyses for the association between an unwanted last birth and symptoms of anxiety and depression.

**S2 Table.** Tests of effect modification of the association between an unwanted last birth and raised symptoms of anxiety and depression.

**S3 Table.** Anxiety and depression considered as separate domains, and an alternative symptom definition.

**S4 Table.** Association between the intention status of the last birth and four indicators of maternal and newborn health care in the same sample.

**S1 Checklist.** STROBE checklist for cross-sectional studies.

