## Supplementary table for "Unintended birth and maternal anxiety and depressive symptoms in Bangladesh: a nationally representative cross-sectional study"

**S1 Table.** Sensitivity analyses for the association between an unwanted last birth and symptoms of anxiety and depression. All estimates are from the full model unless stated.

| **Analysis** | **Estimate (95% CI)** | **P** | **n** |
| --- | --- | --- | --- |
| **At least level 3 (pre-specified primary outcome)** |  |  |  |
| Main analysis (full model) | 1.27 (0.89 to 1.79) | .185 | 9,168 |
| Restricted to births in the past 12 months | 1.35 (0.79 to 2.32) | .274 | 4,123 |
| Excluding women currently pregnant | 1.32 (0.93 to 1.88) | .120 | 8,976 |
| Prevalence ratio, modified Poisson regression | 1.22 (0.90 to 1.66) | .202 | 9,168 |
| Binary exposure: any unintended vs wanted then | 1.28 (1.00 to 1.64) | .051 | 9,168 |
| E-value for the point estimate | 1.74 |  |  |
| **At least level 2 (added after the primary analysis)** |  |  |  |
| Main analysis (full model) | 1.30 (1.05 to 1.61) | .017 | 9,168 |
| Restricted to births in the past 12 months | 1.42 (1.03 to 1.96) | .034 | 4,123 |
| Excluding women currently pregnant | 1.31 (1.06 to 1.63) | .013 | 8,976 |
| Prevalence ratio, modified Poisson regression | 1.18 (1.03 to 1.35) | .015 | 9,168 |
| Binary exposure: any unintended vs wanted then | 1.32 (1.15 to 1.52) | <.001 | 9,168 |
| E-value for the point estimate (confidence limit) | 1.54 (1.18) |  |  |

E-values use the square root of the odds ratio as the approximate risk ratio, as recommended for a common outcome, and express how strongly an unmeasured confounder would have to be associated with both exposure and outcome, over and above the measured covariates, to explain the estimate away. Abbreviations: CI, confidence interval.

**S2 Table.** Tests of effect modification of the association between an unwanted last birth and raised symptoms of anxiety and depression. Odds ratios are for an unwanted compared with a wanted birth, within each stratum, from the full model with the stratifying variable removed.

| **Modifier** | **Present, OR (95% CI)** | **Absent, OR (95% CI)** | **Interaction P** |
| --- | --- | --- | --- |
| **At least level 3 (pre-specified primary outcome)** |  |  |  |
| First birth | 0.84 (0.10 to 6.86) | 1.41 (1.00 to 1.99) | .838 |
| Poorest two wealth quintiles | 1.38 (0.88 to 2.17) | 1.33 (0.77 to 2.29) | .539 |
| Urban residence | 2.86 (1.37 to 5.99) | 1.02 (0.68 to 1.53) | .301 |
| **At least level 2 (added after the primary analysis)** |  |  |  |
| First birth | 1.07 (0.23 to 5.04) | 1.35 (1.10 to 1.66) | .764 |
| Poorest two wealth quintiles | 1.20 (0.91 to 1.59) | 1.43 (1.04 to 1.97) | .518 |
| Urban residence | 1.32 (0.86 to 2.03) | 1.27 (0.99 to 1.63) | .505 |
| Attitude that wife beating is justified | 1.46 (1.02 to 2.09) | 1.34 (1.02 to 1.76) | .410 |
| Unable to refuse sexual intercourse | 1.60 (0.99 to 2.61) | 1.36 (1.05 to 1.75) | .090 |
| Husband alone decides her health care | 2.06 (1.28 to 3.32) | 1.34 (1.04 to 1.72) | .367 |

Stratum-specific estimates are shown only alongside the interaction P value and are not interpreted separately in the absence of evidence for modification. Interaction was tested by a two-degree-of-freedom Wald test of the product terms for a mistimed and for an unwanted birth. Abbreviations: CI, confidence interval; OR, odds ratio.

**S3 Table.** Anxiety and depression considered as separate domains, and an alternative symptom definition. Odds ratios are from the full model, relative to a birth that was wanted at that time.

| **Outcome** | **Prevalence, %** | **Mistimed OR (95% CI)** | **Unwanted OR (95% CI)** | **P, unwanted** |
| --- | --- | --- | --- | --- |
| High anxiety symptoms alone (level 3 or 4) | 3.9 | 1.15 (0.82 to 1.62) | 1.47 (0.98 to 2.21) | .065 |
| High depressive symptoms alone (level 3 or 4) | 3.3 | 1.37 (0.98 to 1.93) | 0.94 (0.59 to 1.51) | .803 |
| Level 4 on either domain (Washington Group disability cut-off) | 2.2 | 1.33 (0.85 to 2.10) | 1.02 (0.56 to 1.83) | .957 |
| Anxiety or depression felt daily or weekly at any intensity | 15.5 | 0.94 (0.77 to 1.15) | 1.08 (0.86 to 1.37) | .504 |

These outcomes were pre-specified as supportive and are not corrected for multiplicity. Abbreviations: CI, confidence interval; OR, odds ratio.

**S4 Table.** Association between the intention status of the last birth and four indicators of maternal and newborn health care in the same sample, before and after adjustment, with the four adjusted comparisons corrected together for multiplicity by the Holm method. Odds ratios are relative to a birth that was wanted at that time.

| **Indicator** | **Mistimed OR (95% CI)** | **Unwanted OR (95% CI)** | **P, unwanted** | **Holm-adjusted P** |
| --- | --- | --- | --- | --- |
| **Unadjusted** |  |  |  |  |
| Four or more antenatal care visits | 0.75 (0.65 to 0.87) | 0.50 (0.42 to 0.60) | <.001 |  |
| Delivery in a health facility | 0.75 (0.64 to 0.87) | 0.45 (0.38 to 0.54) | <.001 |  |
| Postnatal health check for the mother | 1.00 (0.85 to 1.17) | 0.63 (0.53 to 0.76) | <.001 |  |
| Early initiation of breastfeeding | 0.90 (0.77 to 1.06) | 1.29 (1.08 to 1.55) | .006 |  |
| **Full model** |  |  |  |  |
| Four or more antenatal care visits | 0.89 (0.75 to 1.04) | 0.87 (0.70 to 1.08) | .204 | .814 |
| Delivery in a health facility | 0.88 (0.75 to 1.04) | 0.97 (0.77 to 1.21) | .768 | 1.000 |
| Postnatal health check for the mother | 1.11 (0.94 to 1.31) | 0.95 (0.76 to 1.18) | .620 | 1.000 |
| Early initiation of breastfeeding | 0.82 (0.70 to 0.97) | 0.97 (0.79 to 1.20) | .796 | 1.000 |

Weighted prevalence by intention status (wanted, mistimed, unwanted): four or more antenatal care visits 45.6, 39.2 and 30.7%; facility delivery 73.0, 67.6 and 55.7%; postnatal health check 70.9, 70.9 and 61.9%; early initiation of breastfeeding 30.1, 29.1 and 35.3%. The Holm correction was applied to the four adjusted comparisons for an unwanted birth. The lower coverage seen before adjustment was accounted for by education, wealth and parity. Abbreviations: CI, confidence interval; OR, odds ratio.

**S5 Table.** Validation of each derived outcome indicator against the published national estimate.

| **Indicator** | **This analysis, %** | **MICS 2025 national report, %** | **Difference, percentage points** |
| --- | --- | --- | --- |
| Four or more antenatal care visits | 43.4 | 43.3 | 0.1 |
| Delivery in a health facility | 71.2 | 71.0 | 0.2 |
| Postnatal health check for the mother | 70.6 | 70.5 | 0.1 |
| Early initiation of breastfeeding | 30.4 | 30.4 | 0.0 |

Each indicator was derived and compared with the published national estimate before any association with pregnancy intention was examined. This table is not yet cited in the manuscript; a reference to it belongs in the Methods where the four care indicators are defined.
